# Temporal changes in early walking initiation after hip fracture surgery from 2022 to 2025 in a multicentre registry

**DOI:** 10.64898/2026.12.22.26371027

**Authors:** Keisuke Nakamura, Yasushi Kurobe, Keita Sue, Shinichi Sakurai, Shuhei Yamamoto, Yasuyuki Kurasawa, Tetsuroh Tamaru, Asami Fujiwara, Kimito Momose

## Abstract

**Purpose:** To examine calendar-year changes in early walking initiation and postoperative week-1 walking function as process and outcome measures of hip fracture care in a multicentre registry.

**Methods:** We analysed prospectively collected registry data from 2,528 cases with preadmission indoor walking and permission for immediate postoperative full weight bearing at 11 hospitals contributing eligible cases in every year of 2022–2025 in Nagano Prefecture, Japan. The primary outcome was walking initiation on postoperative days (PODs) 0–2. Temporal changes were examined using mixed-effects logistic regression with categorical surgery year, a hospital random intercept, patient characteristics, and injury-to-surgery waiting time. Missing covariates were multiply imputed. The secondary outcome was a Functional Independence Measure (FIM) locomotion score ≥5 at week 1, using discharge scores for earlier discharges.

**Results:** Among 2,312 evaluable cases, early walking rates were 34.0%, 38.5%, 43.2%, 52.3% in 2022–2025. Adjusted odds ratios (95% confidence intervals) versus 2022 were 1.33 (1.01–1.75), 1.82 (1.36–2.44), 2.87 (2.16–3.83), respectively. Findings were similar in complete-case, POD 0–3, and expanded 18-hospital analyses. Among 2,426 cases with evaluable FIM, adjusted odds were higher in 2023 than in 2022; the annual linear-trend estimate was 1.06 (0.95–1.18).

**Conclusion:** Early walking initiation increased after case-mix adjustment and accounting for hospital clustering. Week-1 walking function was better in 2023 than in 2022, without clear evidence of a linear trend.

## Introduction

Recovery of mobility is a central goal after hip fracture surgery. The National Institute for Health and Care Excellence recommends physiotherapy assessment and mobilisation on the day after surgery unless contraindicated [1]. A recent systematic review found that early mobilisation was associated with lower 30-day mortality and complication rates, although a causal effect remains uncertain [2]. In a randomised study of 60 patients, walking on postoperative day (POD) 1 or 2 improved early functional recovery compared with walking on POD 3 or 4 [3]. Observational studies have likewise associated earlier postoperative walking or mobilisation with better walking recovery, discharge outcomes, and other clinical outcomes [4–7].

Early mobilisation is used as a process indicator in hip fracture care [8]. National and local audit studies have reported improvements in aspects of hip fracture care [9–11]. The Spanish registry has also proposed quality indicators, standards, and recommendations to guide improvement [12]. A multisite audit also found that early mobilisation increased from 56% to 70%, although 3-month functional outcomes did not improve [13]. However, most evidence on walking timing concerns its association with subsequent outcomes or evaluates broader packages of care. Multicentre evidence remains limited on calendar-year changes in walking-specific care processes alongside early functional outcomes after accounting for patient case mix, hospital clustering, and changes in participating hospitals.

The present multicentre registry combines ongoing case registration with regular feedback to participating hospitals and educational sessions. Within this setting, we examined changes from 2022 to 2025 in the proportion of patients initiating walking on PODs 0–2 as a process indicator of hip fracture care, accounting for measured patient characteristics, time from injury to surgery, and hospital clustering. The main analysis focused on hospitals contributing eligible cases in all four years. By examining early walking initiation and walking function at postoperative week 1 in parallel, we aimed to characterise whether greater implementation of early walking was accompanied by improvement in early walking function at the registry level. We assessed the robustness of the primary findings using alternative outcome and cohort definitions; the analyses were not designed to estimate the causal effect of early walking initiation on subsequent function.

## Methods

### Study design and data source

This study was an observational secondary analysis of prospectively collected data from the Nagano Hip Fracture Database in Japan and included surgery dates from 1 January 2022 to 31 December 2025. Eighteen hospitals contributed dated eligible cases. Data were extracted on 23 September 2026, after the participating hospitals had completed the required data entry for patients undergoing surgery through 31 December 2025. Some cases overlapped with those included in our previous multicentre cohort study [4]. However, the previous study examined the association between early postoperative ambulation and subsequent walking recovery, whereas the present study examined changes in the proportion of patients initiating walking on PODs 0–2 across years of surgery within the same 11 hospitals.

All participating institutions were acute-care hospitals in Nagano Prefecture, Japan. Participating hospitals provided anonymised data to the coordinating centre through a cloud-based system.

### Study population and eligibility

Eligible cases were patients registered in the Nagano Hip Fracture Database who underwent surgery for hip fracture between 1 January 2022 and 31 December 2025, were ambulatory indoors before admission (unaided or using a cane, walker, or another walking aid), were permitted unrestricted full weight bearing immediately after surgery, and received postoperative rehabilitation. We excluded cases outside the surgery-date window, cases with severe complications that precluded postoperative rehabilitation, and cases with unknown preadmission indoor mobility or absent or unknown permission for immediate postoperative full weight bearing. The recorded preadmission mobility categories do not establish independence from human assistance.

The source export contained 3,619 rows; 35 entirely blank rows were removed before eligibility screening. Cases with missing or uninterpretable surgery dates were retained in the prepared dataset but excluded from analyses by year of surgery. Each outcome analysis included cases with an observed, interpretable value for that outcome. Missing covariates were handled as described below. Fig. 1 summarises participant flow and the outcome-specific analysis populations. The sample size was determined by all available eligible registry cases during the study period; no formal sample-size calculation was performed. The main cohort was restricted to hospitals contributing at least one eligible case in each of the four study years, to reduce changes in the composition of contributing hospitals. The full 18-hospital cohort was retained for supplementary sensitivity analysis.

**Fig. 1.**
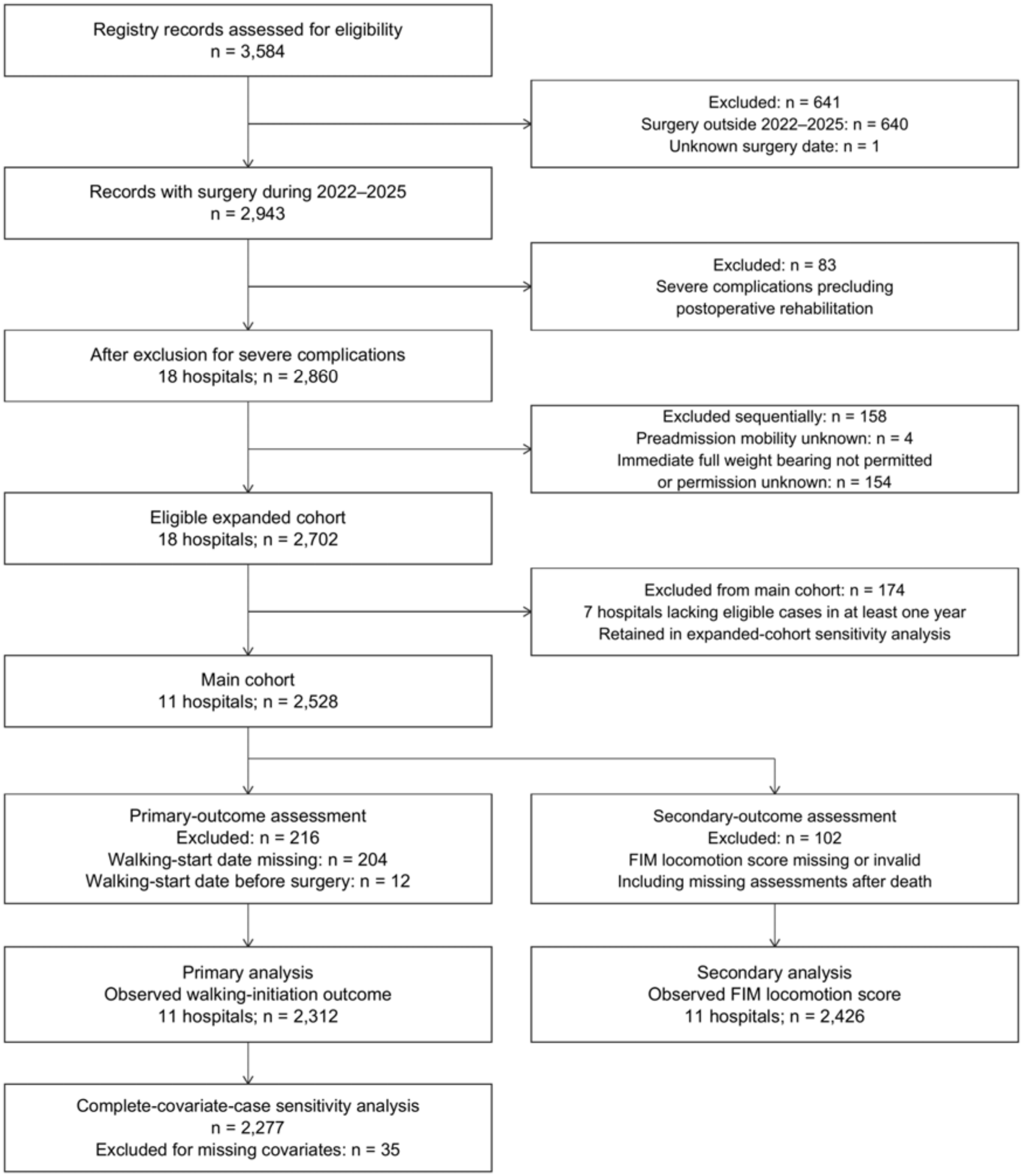
Participant flow and outcome-specific analysis populations. Eligibility required preadmission indoor walking and permission for immediate postoperative full weight bearing. The main cohort included hospitals contributing eligible cases in every study year (2022–2025). Primary and secondary analysis populations were selected separately according to availability of their respective outcomes. Missing or invalid outcomes, including FIM assessments unavailable because of death, were excluded without imputation. Discharge FIM scores were used for discharges before the scheduled week-1 assessment. Missing covariates were multiply imputed, except in the complete-case sensitivity analysis. FIM, Functional Independence Measure

Supplementary Tables S1–S11 are provided in Online Resource 1, and supplementary Figs. SI1–SI4 are provided in Online Resource 2.

### Educational sessions and feedback

Three-hour, lecture-based educational sessions for staff from participating hospitals were held in July 2023, July 2024, and July 2025. The sessions included interim database reports, guidance on using registry data, and lectures from model hospitals selected for comparatively favourable outcomes or quality-of-care indicators. Model hospitals shared practical approaches to improving quality, including how they enabled earlier walking initiation. Feedback was provided in December 2022, February and September 2023, July 2024, January 2025, and August 2025. At each feedback round, reports were distributed by email as PDF files to all participating hospitals. Reports included walking initiation, units of rehabilitation delivered, outcomes, and patient characteristics, and presented overall averages and between-hospital comparisons. The timing of these activities is shown in Fig. SI1. Session attendance and subsequent use of the reports were not measured in the analysis.

### Outcome definitions

The primary outcome was initiation of walking on PODs 0–2. First walking practice was defined as walking practice irrespective of the level of assistance or use of a walking aid; the same definition was applied throughout 2022–2025. We calculated the difference in calendar days between the recorded rehabilitation walking-start date and surgery date, defining the surgery date as POD 0. Walking initiation on PODs 0–2 was classified as early walking, and initiation on POD 3 or later as not early walking. The POD 0–2 window was prespecified on the basis of a previous randomised trial and our earlier registry study, both of which focused on walking initiation by POD 1 or 2 [3,4].

Missing or uninterpretable dates resulted in an indeterminate outcome. An absent walking-start date was not interpreted as evidence that walking had not begun. A broader definition, walking initiation on PODs 0–3, was examined in sensitivity analysis. Blank walking-start dates could represent either missing documentation or no walking initiation; these could not be reliably distinguished from the available records.

The secondary outcome was walking ability at or above the supervision level, assessed using the locomotion item of the Functional Independence Measure (FIM) for walking [14]. Consistent with our previous registry study [4], we used a FIM locomotion score ≥5 at the scheduled postoperative week-1 assessment. For patients discharged before that assessment, the discharge FIM locomotion score was used. Missing or invalid scores were excluded without imputation; assessments unavailable because of death were treated as missing.

### Patient characteristics

We extracted age, sex, body mass index, prefracture dementia-related independence rank [15], indoor mobility (unaided, with a cane, with a walker, or with another assistive device), prefracture residence (home, residential facility, or hospital inpatient), fracture type (trochanteric or femoral neck fracture), histories of respiratory, cardiovascular, and neurological disease, surgical procedure (osteosynthesis, hemiarthroplasty, or other procedures), and the registry-recorded waiting time from injury to surgery in days. For this analysis, the binary cognitive-impairment variable was operationalised as ranks IIa, IIb, IIIa, IIIb, IV, or M versus independence or rank I [4]. This operational definition does not imply the absence of dementia in rank I.

Adjustment covariates were selected on the basis of previous studies and clinical knowledge to account for differences in patient case mix across surgery years [4,16,17]. The adjusted model included age, sex, cognitive impairment, prefracture indoor mobility, prefracture residence, fracture type, histories of respiratory, cardiovascular, and neurological disease, and waiting time from injury to surgery. Age and waiting time were modelled continuously; the other covariates were categorical.

### Statistical analysis

Patient characteristics were summarised overall and by year of surgery using means and standard deviations, medians and interquartile ranges, or counts and percentages. Percentages were calculated among non-missing observations. Annual outcome proportions were reported with Wilson 95% confidence intervals (CIs) [18], with missing outcomes reported separately. Monthly and hospital-specific annual plots were descriptive.

To examine calendar-year changes in early walking initiation on postoperative days (PODs) 0–2 while accounting for patient clustering within hospitals, we used mixed-effects logistic regression with a hospital-level random intercept. Model 1 included year of surgery as a categorical variable, with 2022 as the reference; Model 2 additionally included the patient characteristics and waiting time from injury to surgery specified above. Results were reported as odds ratios (ORs) with 95% CIs. The model treating year of surgery as a categorical variable was the primary analysis, allowing year-specific differences without imposing a linear temporal pattern. A separate adjusted model treated year of surgery as a continuous variable, coded as 0, 1, 2, and 3 for 2022, 2023, 2024, and 2025, respectively, to summarise a linear trend in log odds per one-year increase. This supplementary model assumed a constant annual odds ratio rather than a constant annual change in outcome probability. The absence of clear evidence of a linear trend was not interpreted as the absence of year-specific differences.

Missing covariates were handled using multiple imputation by chained equations with 50 datasets and 20 iterations [19]. Imputation methods were predictive mean matching for numeric variables, including waiting time from injury to surgery, logistic regression for binary variables, multinomial logistic regression for nominal variables, and proportional-odds regression for dementia-related independence rank. Cognitive impairment was derived after imputation of this rank. Imputation models included the relevant outcome, categorical year and hospital, and adjustment covariates. Outcomes, year, and hospital were not imputed. Imputation was performed separately within each applicable analysis cohort, assuming covariates were missing at random conditional on the included variables. Estimates were pooled using Rubin’s rules.

Case-mix-standardised probabilities of early walking were calculated by assigning each year of surgery to all patients in each imputed primary-analysis dataset, retaining other characteristics and waiting time from injury to surgery, and averaging predicted probabilities with the hospital random intercept set to zero. Estimates and 95% CIs were pooled on the logit scale using Rubin’s rules and delta-method within-imputation variances, then back-transformed to probabilities.

For early walking initiation on PODs 0–2, exploratory comparisons between all six pairs of years were derived from Model 2 coefficients and their full covariance matrix within each imputed dataset and pooled using Rubin’s rules. Holm-adjusted and unadjusted P values were reported with pointwise 95% CIs. The secondary outcome, FIM locomotion score ≥5 at postoperative week 1, was analysed separately using the same model structure to examine calendar-year changes in early walking function among patients with evaluable FIM in the 11-hospital cohort.

Sensitivity analyses for early walking used complete covariate cases, an alternative POD 0–3 definition, and the expanded 18-hospital cohort. An additional complete-case analysis classified all blank walking-start dates as no early walking, while dates preceding surgery remained unknown. Patient characteristics were compared descriptively by primary-outcome availability, and missingness was summarised by hospital and year. Extreme-case bounds classified all missing primary outcomes within each year as either early or no early walking, using all eligible main-cohort cases as the denominator. These assumption-based bounds describe unadjusted proportions, not CIs. Secondary and sensitivity analyses were interpreted as supportive or exploratory; multiplicity adjustment was applied only to the six pairwise year comparisons.

Model convergence, singular fits, and collinearity were assessed. Imputation diagnostics included trace plots, observed and imputed distributions, and logged events. Analyses used R version 4.3.2 with lme4 and mice. P values were two-sided, with a nominal significance threshold of 0.05.

### Ethics

The study was approved by the Ethics Committee of the School of Medicine, Shinshu University (approval number 4541; 12 November 2019), under the same approval and consent arrangements as the earlier registry study [4]. An amendment extending the study period was approved on 6 November 2024. The committee waived individual informed consent; study information was made public at participating sites, with an opportunity for patients or their representatives to opt out.

## Results

### Participant flow and patient characteristics

Of 3,584 registry records, 640 were excluded because surgery occurred outside the study period (2022– 2025), one because the surgery date was unknown, and 83 because severe complications precluded postoperative rehabilitation. Among the remaining 2,860 cases from 18 hospitals, four with unknown preadmission indoor mobility and a further 154 without confirmed permission for immediate postoperative full weight bearing were excluded, leaving 2,702 eligible cases. The main cohort comprised 2,528 cases from 11 hospitals contributing eligible cases in each of the four study years. The remaining 174 cases from seven hospitals were included only in the expanded-cohort sensitivity analysis (Fig. 1; Table S4).

The main cohort included 518, 781, 532, and 697 cases in 2022, 2023, 2024, and 2025, respectively. Median age was 87 years (interquartile range, 80–91; range, 27–105). Female sex was recorded in 1,966 cases (77.8% of cases with available sex data). Cognitive impairment, defined as dementia-related independence rank IIa or higher, including rank M, was present in 45.8% of cases with available data. Participant characteristics are presented in Table 1.

**Table 1.** Participant characteristics by surgery year.

| **Characteristic** | **Overall<br>N = 2528** | **2022<br>N = 518** | **2023<br>N = 781** | **2024<br>N = 532** | **2025<br>N = 697** |
|---|---|---|---|---|---|
| Participants, n | 2528 | 518 | 781 | 532 | 697 |
| Hospitals, n | 11 | 11 | 11 | 11 | 11 |
| Age, years, median [IQR] | 87.0 [80.0, 91.0] | 87.0 [81.0, 91.0] | 86.5 [79.0, 91.0] | 87.0 [80.0, 92.0] | 87.0 [80.0, 91.0] |
| Female sex, n (%) | 1966 (77.8) | 396 (76.4) | 586 (75.0) | 427 (80.4) | 557 (79.9) |
| BMI, kg/m<sup>2</sup>, mean (SD) | 20.4 (3.4) | 20.5 (3.5) | 20.3 (3.4) | 20.4 (3.6) | 20.3 (3.3) |
| Cognitive impairment, n (%) | 1151 (45.8) | 249 (48.8) | 328 (42.2) | 250 (47.1) | 324 (46.6) |
| **Prefracture indoor mobility, n (%)** |  |  |  |  |  |
| Unaided walking | 1434 (56.7) | 307 (59.3) | 421 (53.9) | 289 (54.3) | 417 (59.8) |
| Cane | 457 (18.1) | 75 (14.5) | 170 (21.8) | 105 (19.7) | 107 (15.4) |
| Walker | 541 (21.4) | 109 (21.0) | 163 (20.9) | 118 (22.2) | 151 (21.7) |
| Other walking aid | 96 (3.8) | 27 (5.2) | 27 (3.5) | 20 (3.8) | 22 (3.2) |
| **Prefracture residence, n (%)** |  |  |  |  |  |
| Home | 1992 (78.8) | 417 (80.5) | 646 (82.7) | 403 (75.8) | 526 (75.6) |
| Residential facility | 482 (19.1) | 91 (17.6) | 117 (15.0) | 117 (22.0) | 157 (22.6) |
| Hospital inpatient | 53 (2.1) | 10 (1.9) | 18 (2.3) | 12 (2.3) | 13 (1.9) |
| **Fracture type, n (%)** |  |  |  |  |  |
| Femoral neck fracture | 1366 (54.1) | 273 (52.8) | 426 (54.6) | 280 (52.6) | 387 (55.5) |
| Trochanteric fracture | 1160 (45.9) | 244 (47.2) | 354 (45.4) | 252 (47.4) | 310 (44.5) |
| **Medical history, n (%)** |  |  |  |  |  |
| Respiratory disease | 252 (10.0) | 58 (11.2) | 80 (10.3) | 50 (9.4) | 64 (9.3) |
| Cardiovascular disease | 620 (24.6) | 137 (26.4) | 188 (24.1) | 114 (21.4) | 181 (26.3) |
| Neurological disease | 355 (14.1) | 91 (17.6) | 117 (15.0) | 61 (11.5) | 86 (12.5) |
| **Surgical procedure, n (%)** |  |  |  |  |  |
| Internal fixation | 1569 (62.1) | 331 (63.9) | 496 (63.5) | 341 (64.1) | 401 (57.6) |
| Hemiarthroplasty | 930 (36.8) | 185 (35.7) | 270 (34.6) | 189 (35.5) | 286 (41.1) |
| Other | 28 (1.1) | 2 (0.4) | 15 (1.9) | 2 (0.4) | 9 (1.3) |
| Waiting time from injury to surgery, days, median [IQR] | 2.0 [1.0, 4.0] | 2.0 [1.0, 4.0] | 2.0 [1.0, 4.0] | 2.0 [1.0, 4.0] | 2.0 [1.0, 5.0] |

Observed data before imputation: 2,528 eligible cases from 11 hospitals contributing eligible cases in every study year.
Categorical percentages use non-missing values as denominators. Missing values are reported in Table S3.
Cognitive impairment denotes ranks IIa, IIb, IIIa, IIIb, IV, or M on the Japanese dementia-related independence scale.
BMI, body mass index; IQR, interquartile range; SD, standard deviation.

### Annual early walking rates

The primary outcome was evaluable in 2,312 cases; 216 of 2,528 eligible main-cohort cases had missing or indeterminate outcomes. Annual early walking rates were 162/476 (34.0%) in 2022, 272/706 (38.5%) in 2023, 211/488 (43.2%) in 2024, 336/642 (52.3%) in 2025 (Table 2). The observed increase from 2022 to 2025 was 18.3 percentage points.

**Table 2.** Observed postoperative walking outcomes by surgery year.

| **Year** | **Eligible N** | **Evaluable N** | **Events** | **Rate % (95% CI)** | **Missing n (%)** |
|---|---|---|---|---|---|
| **Walking initiation on PODs 0–2** |  |  |  |  |  |
| 2022 | 518 | 476 | 162 | 34.0 (29.9–38.4) | 42 (8.1) |
| 2023 | 781 | 706 | 272 | 38.5 (35.0–42.2) | 75 (9.6) |
| 2024 | 532 | 488 | 211 | 43.2 (38.9–47.7) | 44 (8.3) |
| 2025 | 697 | 642 | 336 | 52.3 (48.5–56.2) | 55 (7.9) |
| **Walking initiation on PODs 0–3** |  |  |  |  |  |
| 2022 | 518 | 476 | 263 | 55.3 (50.8–59.7) | 42 (8.1) |
| 2023 | 781 | 706 | 381 | 54.0 (50.3–57.6) | 75 (9.6) |
| 2024 | 532 | 488 | 280 | 57.4 (52.9–61.7) | 44 (8.3) |
| 2025 | 697 | 642 | 445 | 69.3 (65.6–72.8) | 55 (7.9) |
| **FIM locomotion score ≥5 at postoperative week 1** |  |  |  |  |  |
| 2022 | 518 | 477 | 86 | 18.0 (14.8–21.7) | 41 (7.9) |
| 2023 | 781 | 752 | 183 | 24.3 (21.4–27.5) | 29 (3.7) |
| 2024 | 532 | 518 | 97 | 18.7 (15.6–22.3) | 14 (2.6) |
| 2025 | 697 | 679 | 157 | 23.1 (20.1–26.4) | 18 (2.6) |

Rates use evaluable outcomes as the denominator; missing percentages use the eligible cohort in each year. Confidence intervals are Wilson 95% intervals.
FIM locomotion score ≥5 includes supervision-level performance. CI, confidence interval; FIM, Functional Independence Measure; POD, postoperative day.

In Model 2, adjusted ORs (95% CIs) relative to 2022 were 1.33 (1.01–1.75), 1.82 (1.36–2.44), 2.87 (2.16–3.83) in 2023, 2024, and 2025, respectively (Table 3). Corresponding P values were 0.040, <0.001, <0.001. The separate linear-trend model yielded an adjusted OR of 1.42 (95% CI 1.30–1.56) per one-year increase in year of surgery (P < 0.001). Case-mix-standardised probabilities were 30.6% (95% CI 21.2–42.0), 36.3% (95% CI 26.1–47.8), 42.8% (95% CI 31.6–54.8), 52.7% (95% CI 41.0–64.1), respectively (Fig. 2). Monthly rates fluctuated; Fig. SI1 shows these rates alongside the timing of educational sessions and feedback. Hospital-specific annual rates are shown in Fig. SI2. Exploratory pairwise year comparisons, including comparisons with 2023 and 2024, are provided in Table S9. For 2024 versus 2023, 2025 versus 2023, and 2025 versus 2024, adjusted ORs were 1.37 (95% CI 1.05–1.78), 2.15 (1.68–2.77), and 1.58 (1.20–2.07), respectively; Holm-adjusted P values were 0.043, <0.001, and 0.003.

**Fig. 2.**
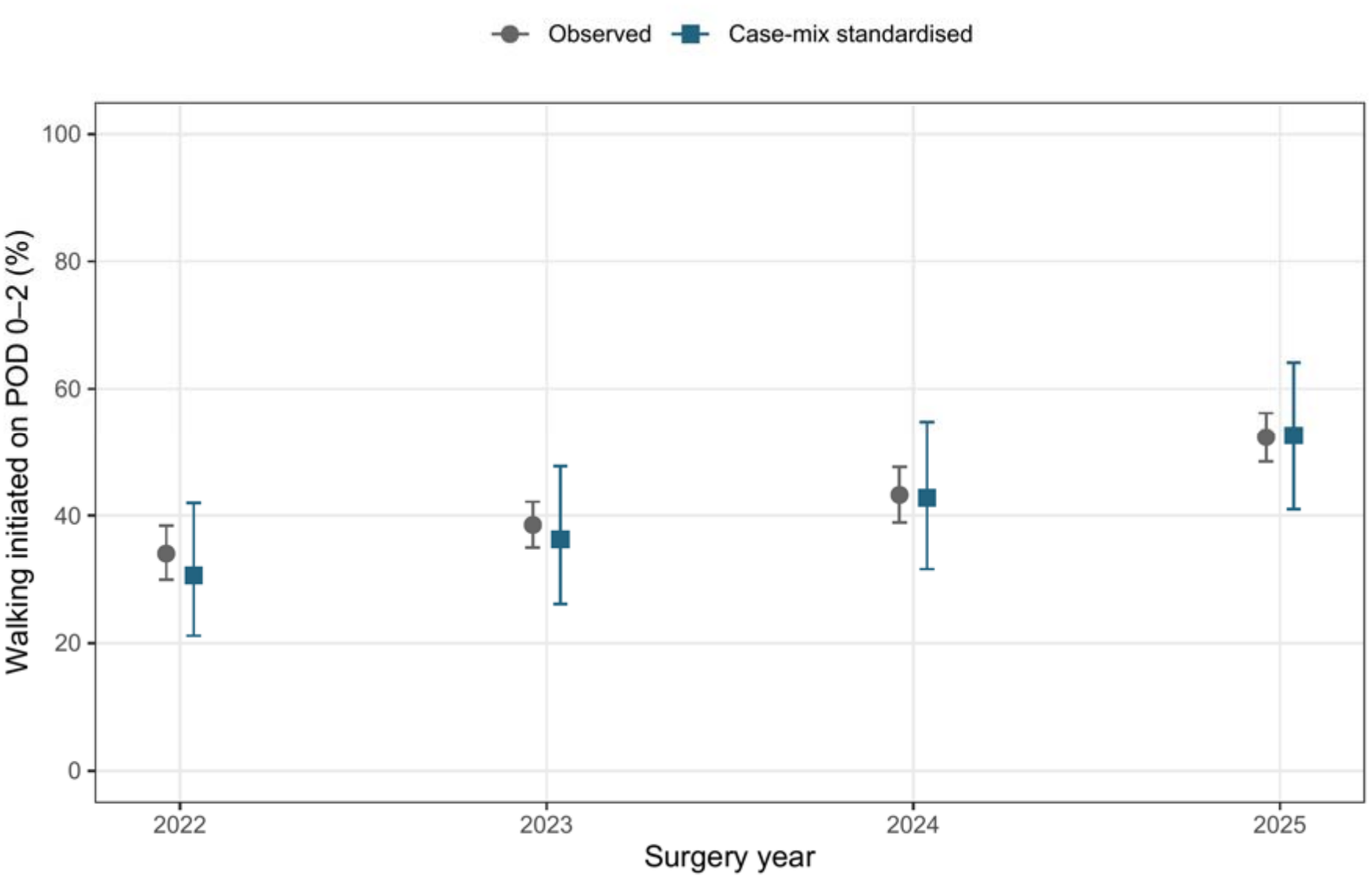
Observed and case-mix-standardised rates of walking initiation on PODs 0–2. Observed and case-mix-standardised probabilities in the main 11-hospital cohort (2,312 evaluable cases). Observed intervals are Wilson 95% confidence intervals. Standardised probabilities assign each year to the same case mix, including waiting time from injury to surgery, with the hospital random intercept set to zero, and are pooled across 50 imputed datasets on the logit scale. They do not integrate over the hospital random-effect distribution. POD, postoperative day

**Table 3.** Association of surgery year with walking initiation on PODs 0–2.

| **Comparison** | **Model 1 OR (95% CI)** | **P** | **Model 2 aOR (95% CI)** | **P** |
|---|---|---|---|---|
| 2022 (reference) | 1.00 (reference) | — | 1.00 (reference) | — |
| 2023 vs 2022 | 1.35 (1.05–1.75) | 0.021 | 1.33 (1.01–1.75) | 0.040 |
| 2024 vs 2022 | 1.71 (1.30–2.25) | <0.001 | 1.82 (1.36–2.44) | <0.001 |
| 2025 vs 2022 | 2.69 (2.06–3.51) | <0.001 | 2.87 (2.16–3.83) | <0.001 |
| Per one-year increase* | — | — | 1.42 (1.30–1.56) | <0.001 |

Primary analysis: 2,312 evaluable cases from the 11 hospitals contributing eligible cases in all four years; reference year, 2022.
Model 1 includes surgery year and a hospital random intercept. Model 2 additionally includes age, sex, cognitive impairment, prefracture indoor mobility, prefracture residence, fracture type, histories of respiratory, cardiovascular, and neurological disease, and waiting time from injury to surgery. Waiting time was modelled continuously.
Adjusted estimates were pooled across 50 multiply imputed datasets using Rubin’s rules. Outcomes were not imputed.
\*From a separate adjusted model estimating a linear trend in log odds per one-year increase. OR, odds ratio; aOR, adjusted odds ratio; CI, confidence interval.

### Sensitivity analyses

The complete-case analysis included 2,277 cases, with a 2025-versus-2022 adjusted OR of 2.87 (2.15–3.82) (Table S1). Using PODs 0–3, observed rates increased from 55.3% to 69.3%; the corresponding adjusted OR was 2.59 (1.95–3.46).

The expanded cohort from all 18 hospitals included 2,702 eligible cases and 2,482 evaluable primary outcomes. The adjusted OR for 2025 versus 2022 was 2.92 (95% CI 2.20–3.87), consistent with the main 11-hospital result (Tables S1 and S10). Expanded-cohort observed outcomes are presented in Table S11.

Assigning all 204 blank walking-start dates to no early walking yielded 2,516 evaluable cases in the 11-hospital cohort. The adjusted complete-case analysis included 2,476 cases; the 2025-versus-2022 OR was 2.78 (2.09–3.70) (Table S8). This supported the direction of the primary association under the alternative assumption.

Assigning every missing 2022 outcome to early walking and every missing 2025 outcome to non-early walking yielded rates of 39.38% and 48.21%, respectively (difference 8.82 percentage points; Table S5). Missing-outcome assignments alone therefore could not reverse this unadjusted comparison within the main cohort.

### Walking function at postoperative week 1

Week-1 FIM locomotion score was observed in 2,426 cases and missing in 102. Rates of FIM locomotion score ≥5 were 18.0%, 24.3%, 18.7%, 23.1% (Table 2; Fig. SI3). Adjusted ORs relative to 2022 were 1.46 (1.03–2.07), 1.10 (0.75–1.63), 1.40 (0.97–2.01) in 2023, 2024, and 2025, respectively (Table S2). The annual linear-trend estimate was 1.06 (0.95–1.18) (P = 0.315), providing no clear evidence of a consistent linear increase. Adjusted odds were higher in 2023 than in 2022, but the pattern across years was not uniform. Missing FIM proportions were 7.9%, 3.7%, 2.6%, 2.6%.

### Missingness and diagnostics

Thirty-five cases in the primary outcome cohort lacked at least one adjustment covariate before imputation. Missingness by variable and year is reported in Table S3 and Fig. SI4. All fitted models converged without singular fits. No substantial collinearity or logged events during multiple imputation were detected. Cases with missing primary outcomes were older than evaluable cases (median 91 versus 86 years) and more often had cognitive impairment (78.4% versus 42.8%). Characteristics by outcome availability and hospital-by-year missingness are shown in Tables S6 and S7.

## Discussion

### Statement of principal findings

Early walking initiation became more frequent from 2022 to 2025 in 11 hospitals contributing eligible cases in every year. The observed proportion increased by 18.3 percentage points, and the association persisted after adjustment for measured case mix and time from injury to surgery and accounting for hospital clustering. Complete-case and expanded 18-hospital analyses were consistent with the main finding. Week-1 FIM locomotion score ≥5 was more frequent in the adjusted comparison for 2023 than for 2022, without clear evidence of a consistent linear annual increase.

#### Interpretation within the context of the wider literature

The observed improvement is consistent with registry and audit reports. The Spanish National Hip Fracture Registry proposed quality indicators and recommendations [12], and a subsequent evaluation reported improvements in six of seven indicators, including an increase in first-POD mobilisation from 58.9% to 70.3% [11]. English audit initiatives also reported improved care processes [9,10,13]. A systematic review identified potential benefits of care pathways and orthogeriatric models for guideline adherence, while effects varied and evidence for some strategies, including audit and feedback, was limited [20]. Broader evidence indicates that audit and feedback can produce small to moderate improvements in professional practice [21], while educational meetings probably produce small improvements [22]. In the present registry, feedback included between-hospital comparisons, and educational sessions shared practical approaches from participating hospitals. These activities provided opportunities to review practice and exchange experience. Whether they contributed to the observed increase in early walking remains uncertain; the adjusted association with surgery year does not establish such a contribution.

Definitions and timing of early mobilisation vary across studies [2]. Because the present study assessed the initiation of actual walking practice [4], direct comparisons of proportions with previous studies should be interpreted cautiously.

The adjusted odds of FIM locomotion score ≥5 at postoperative week 1 were higher in 2023 than in 2022, but there was no clear evidence of a consistent linear increase. The hospital random intercept accounted for between-hospital variation in baseline outcome odds and could reflect stable differences in rehabilitation delivery between hospitals. However, it did not explicitly adjust for rehabilitation dose or physical activity and did not account for within-hospital changes in these factors over time or differences between individual patients. These unmeasured factors may have influenced functional outcomes, but the present analysis cannot establish why a clear linear trend was not observed. Previous registry studies and trials have examined rehabilitation frequency, duration, and intensity in relation to discharge and functional outcomes [23–27], and reviews support exercise-based rehabilitation [28–30]. Very low physical activity during acute admission has also been documented after hip fracture [31]. In a study assessing recovery at least 6 months after hip fracture, older age, dementia, and greater comorbidity burden were associated with a lower probability of recovering pre-fracture function [32]. These findings support collecting patient-level rehabilitation and physical activity data over time alongside functional outcomes in future registry studies. Whether these factors should be adjusted for depends on the causal question, because they may lie on pathways linking changes in care to functional recovery.

#### Strengths and limitations

The multicentre design and restriction to the same 11 contributing hospitals allowed examination of calendar-year changes while reducing variation in which hospitals contributed cases. Similar estimates in the expanded 18-hospital cohort support the robustness of the later-year association. Restriction to hospitals contributing eligible cases in every study year may limit generalisability to intermittently contributing hospitals.

Several limitations affect interpretation. First, this observational study examined calendar-year changes rather than the effects of specific registry activities. Attendance at educational sessions, use of feedback reports, and concurrent changes in hospital practice were not measured. Without a design that separates these activities from secular trends and other changes in care, the observed increase cannot be attributed to feedback or education. Second, 8.5% of eligible cases lacked an interpretable primary outcome. Cases with missing walking outcomes were older and more often had cognitive impairment. Imputation of covariates does not address this selection. Extreme-case bounds support the direction of the unadjusted comparison but do not establish robustness of adjusted associations. Third, potentially important factors affecting the feasibility of early walking, including postoperative delirium, were not measured or adjusted for, and residual confounding may remain [16]. Finally, the study was restricted to participating hospitals in one Japanese prefecture, which limits generalisability to other regions and healthcare settings. Restriction to patients who were ambulatory indoors before admission and permitted unrestricted full weight bearing immediately after surgery, together with the exclusion of cases with severe complications precluding rehabilitation, registry participation, and outcome ascertainment, limits generalisability to all surgically treated patients. FIM analyses were exploratory and used a supervision-level threshold rather than complete independence.

#### Implications for policy practice and research

Early walking can serve as a measurable rehabilitation process indicator, alongside functional outcomes and clinical reasons for delay. Future registry studies should record the frequency, duration, and content of rehabilitation, as well as participation in educational sessions, use of feedback, and changes in hospital practice. Estimating whether earlier walking initiation improves subsequent function would require a separate causal analysis addressing factors that influence both walking timing and functional recovery.

Evaluating the effects of specific activities would require a dedicated design with appropriate comparison groups or a clearly defined intervention time point and sufficient observations before and after implementation, while accounting for concurrent changes in care.

## Conclusions

Among 11 hospitals contributing eligible cases in each study year to a multicentre registry in Nagano Prefecture, Japan, the proportion of patients initiating walking on PODs 0–2 increased from 2022 to 2025 after adjustment for measured patient characteristics and time from injury to surgery and accounting for hospital clustering. Sensitivity analyses were consistent with this finding. Walking function at postoperative week 1 was better in 2023 than in 2022, but there was no clear evidence of a consistent linear increase.

## Declarations

Ethics approval and consent

Shinshu University School of Medicine, approval number 4541; amendment extending the study period approved on 6 November 2024. Individual informed consent was waived, with an opt-out process (see Methods).

## Author contributions

Keisuke Nakamura: Conceptualization, Formal analysis, Project administration, Supervision, Writing – original draft. Yasushi Kurobe: Methodology, Formal analysis. Keita Sue: Investigation, Data curation. Shinichi Sakurai: Investigation, Data curation. Shuhei Yamamoto: Writing – review & editing. Yasuyuki Kurasawa: Writing – review & editing. Tetsuroh Tamaru: Writing – review & editing. Asami Fujiwara: Investigation, Data curation. Kimito Momose: Supervision, Writing – review & editing. All authors reviewed and approved the final version of the manuscript.

## Data availability

Requests for access to the de-identified data analysed in this study may be directed to the corresponding author. Reasonable requests will be considered subject to applicable ethical and institutional requirements.

## Acknowledgments

We thank the participating hospitals and their staff for their contributions to data collection and registration in the Nagano Hip Fracture Database.

