## Supplementary Tables S1-S11 for "Temporal changes in early walking initiation after hip fracture surgery from 2022 to 2025 in a multicentre registry"

Online Resource 1

Supplementary Tables S1–S11

### Temporal changes in early walking initiation after hip fracture surgery from 2022 to 2025 in a multicentre registry


Archives of Osteoporosis



**Authors:** Keisuke Nakamura[1], Yasushi Kurobe[2], Keita Sue[3], Shinichi Sakurai[4], Shuhei Yamamoto[5], Yasuyuki Kurasawa[6], Tetsuroh Tamaru[7], Asami Fujiwara[8], and Kimito Momose[1]

**Affiliations:**

[1] Department of Physical Therapy, School of Health Sciences, Shinshu University, Matsumoto, Nagano, Japan

[2] Department of Rehabilitation, Fujimi-Kogen Hospital, Fujimi-Kogen Medical Center, Fujimi, Nagano, Japan

[3] Department of Rehabilitation, JA Nagano Kouseiren, Kakeyu-Misayama Rehabilitation Center Kakeyu Hospital, Ueda, Nagano, Japan

[4] Department of Rehabilitation, Saku Central Hospital, Saku, Nagano, Japan

[5] Department of Rehabilitation, Shinshu University Hospital, Matsumoto, Nagano, Japan

[6] Division of Physical Therapy, Department of Rehabilitation, Faculty of Health Sciences, Nagano University of Health and Medicine, Nagano, Japan

[7] Department of Rehabilitation, Nagano Chuo Hospital, Nagano, Nagano, Japan

[8] Department of Rehabilitation, Iida Municipal Hospital, Iida, Nagano, Japan

Corresponding author: Keisuke Nakamura

Corresponding author affiliation: Department of Physical Therapy, School of Health Sciences, Shinshu University, 3-1-1 Asahi, Matsumoto, Nagano 390-8621, Japan

Corresponding author email: keipons08@shinshu-u.ac.jp

Table S1 Sensitivity analyses of the association between surgery year and early walking initiation

| Analysis | N | Hospitals | Comparison | aOR (95% CI) | P value |
| --- | --- | --- | --- | --- | --- |
| Main analysis 11 hospitals | 2312 | 11 | 2023 vs 2022 | 1.33 (1.01–1.75) | 0.040 |
| Main analysis 11 hospitals | 2312 | 11 | 2024 vs 2022 | 1.82 (1.36–2.44) | <0.001 |
| Main analysis 11 hospitals | 2312 | 11 | 2025 vs 2022 | 2.87 (2.16–3.83) | <0.001 |
| Complete cases 11 hospitals | 2277 | 11 | 2023 vs 2022 | 1.32 (1.00–1.74) | 0.048 |
| Complete cases 11 hospitals | 2277 | 11 | 2024 vs 2022 | 1.80 (1.34–2.42) | <0.001 |
| Complete cases 11 hospitals | 2277 | 11 | 2025 vs 2022 | 2.87 (2.15–3.82) | <0.001 |
| POD 0–3 11 hospitals | 2312 | 11 | 2023 vs 2022 | 1.03 (0.79–1.35) | 0.804 |
| POD 0–3 11 hospitals | 2312 | 11 | 2024 vs 2022 | 1.30 (0.98–1.73) | 0.074 |
| POD 0–3 11 hospitals | 2312 | 11 | 2025 vs 2022 | 2.59 (1.95–3.46) | <0.001 |
| Expanded cohort 18 hospitals | 2482 | 18 | 2023 vs 2022 | 1.34 (1.02–1.76) | 0.036 |
| Expanded cohort 18 hospitals | 2482 | 18 | 2024 vs 2022 | 1.86 (1.39–2.48) | <0.001 |
| Expanded cohort 18 hospitals | 2482 | 18 | 2025 vs 2022 | 2.92 (2.20–3.87) | <0.001 |

All models use the same patient case-mix adjustment and a hospital random intercept as Model 2 in Table 3. The main MI estimates are repeated to facilitate comparison.

Complete-case analysis includes only participants with all model covariates observed. The PODs 0–3 analysis uses walking initiation by the end of postoperative day 3 as the outcome.

The expanded cohort includes 18 hospitals (2,702 eligible cases; 2,482 evaluable primary outcomes); the main cohort includes 11 hospitals contributing eligible cases in every study year. All clinical eligibility restrictions apply to both cohorts.

Covariates were imputed separately within each MI analysis cohort. Outcomes were not imputed. aOR, adjusted odds ratio; CI, confidence interval; MI, multiple imputation; POD, postoperative day.

Table S2 Association of surgery year with FIM locomotion score ≥5 at postoperative week 1

| Comparison | Model 1 OR (95% CI) | P | Model 2 aOR (95% CI) | P |
| --- | --- | --- | --- | --- |
| 2022 (reference) | 1.00 (reference) | — | 1.00 (reference) | — |
| 2023 vs 2022 | 1.46 (1.09–1.95) | 0.012 | 1.46 (1.03–2.07) | 0.035 |
| 2024 vs 2022 | 1.10 (0.80–1.53) | 0.556 | 1.10 (0.75–1.63) | 0.616 |
| 2025 vs 2022 | 1.35 (0.99–1.82) | 0.056 | 1.40 (0.97–2.01) | 0.073 |
| Per one-year increase* | — | — | 1.06 (0.95–1.18) | 0.315 |

Secondary analysis within the main 11-hospital cohort: 2,426 cases with observed FIM; 102 eligible cases had missing or invalid FIM.

Model 1 includes surgery year and a hospital random intercept. Model 2 additionally includes age, sex, cognitive impairment, prefracture indoor mobility, prefracture residence, fracture type, histories of respiratory, cardiovascular, and neurological disease, and waiting time to surgery. Age and waiting time were modelled continuously. Waiting time is the registry-recorded number of days from injury to surgery.

Adjusted estimates were pooled across 50 multiply imputed datasets using Rubin’s rules. Outcomes were not imputed.

FIM, Functional Independence Measure. FIM locomotion score ≥5 includes supervision-level performance and is not equivalent to complete independence.

*From a separate adjusted model estimating a linear trend in log odds per one-year increase. OR, odds ratio; aOR, adjusted odds ratio; CI, confidence interval.

Discharge FIM was used for discharges before week 1; deaths before assessment had missing FIM.

Table S3 Missing or indeterminate values in the eligible cohort before imputation

| Variable | Overall | 2022 | 2023 | 2024 | 2025 |
| --- | --- | --- | --- | --- | --- |
| Age | 6 (0.2) | 0 (0.0) | 5 (0.6) | 1 (0.2) | 0 (0.0) |
| Sex | 1 (0.0) | 0 (0.0) | 0 (0.0) | 1 (0.2) | 0 (0.0) |
| BMI | 24 (0.9) | 3 (0.6) | 12 (1.5) | 7 (1.3) | 2 (0.3) |
| Dementia-related independence rank | 15 (0.6) | 8 (1.5) | 4 (0.5) | 1 (0.2) | 2 (0.3) |
| Cognitive impairment | 15 (0.6) | 8 (1.5) | 4 (0.5) | 1 (0.2) | 2 (0.3) |
| Prefracture indoor mobility | 0 (0.0) | 0 (0.0) | 0 (0.0) | 0 (0.0) | 0 (0.0) |
| Prefracture residence | 1 (0.0) | 0 (0.0) | 0 (0.0) | 0 (0.0) | 1 (0.1) |
| Fracture type | 2 (0.1) | 1 (0.2) | 1 (0.1) | 0 (0.0) | 0 (0.0) |
| Respiratory disease history | 10 (0.4) | 0 (0.0) | 1 (0.1) | 0 (0.0) | 9 (1.3) |
| Cardiovascular disease history | 10 (0.4) | 0 (0.0) | 1 (0.1) | 0 (0.0) | 9 (1.3) |
| Neurological disease history | 11 (0.4) | 0 (0.0) | 1 (0.1) | 0 (0.0) | 10 (1.4) |
| Surgical procedure | 1 (0.0) | 0 (0.0) | 0 (0.0) | 0 (0.0) | 1 (0.1) |
| Waiting time to surgery | 7 (0.3) | 1 (0.2) | 2 (0.3) | 3 (0.6) | 1 (0.1) |
| Walking initiation on POD 0-2 | 216 (8.5) | 42 (8.1) | 75 (9.6) | 44 (8.3) | 55 (7.9) |
| Walking initiation on POD 0-3 | 216 (8.5) | 42 (8.1) | 75 (9.6) | 44 (8.3) | 55 (7.9) |
| Week-1 FIM locomotion score ≥5 | 102 (4.0) | 41 (7.9) | 29 (3.7) | 14 (2.6) | 18 (2.6) |

Values are n (%). Main-cohort denominators: overall 2,528; 2022, 518; 2023, 781; 2024, 532; 2025, 697.

Missing walking outcomes include 12 dates preceding surgery. Other variable definitions and denominators follow Table 1.

Cognitive impairment is derived from dementia-related independence; these are not independently imputed.

Table S4 Eligible participants by hospital and surgery year

| Hospital code | 2022 | 2023 | 2024 | 2025 | Total | Contributes in all years |
| --- | --- | --- | --- | --- | --- | --- |
| Hospital 02 | 5 | 24 | 4 | 36 | 69 | Yes |
| Hospital 03 | 53 | 62 | 47 | 42 | 204 | Yes |
| Hospital 04 | 123 | 84 | 102 | 61 | 370 | Yes |
| Hospital 07 | 0 | 0 | 1 | 12 | 13 | No |
| Hospital 08 | 69 | 219 | 114 | 185 | 587 | Yes |
| Hospital 09 | 45 | 66 | 49 | 22 | 182 | Yes |
| Hospital 11 | 82 | 91 | 81 | 79 | 333 | Yes |
| Hospital 12 | 11 | 17 | 41 | 33 | 102 | Yes |
| Hospital 13 | 46 | 81 | 19 | 30 | 176 | Yes |
| Hospital 16 | 11 | 33 | 17 | 11 | 72 | Yes |
| Hospital 17 | 19 | 45 | 4 | 130 | 198 | Yes |
| Hospital 18 | 35 | 0 | 0 | 0 | 35 | No |
| Hospital 19 | 54 | 59 | 54 | 68 | 235 | Yes |
| Hospital 20 | 0 | 0 | 19 | 19 | 38 | No |
| Hospital 21 | 0 | 0 | 17 | 0 | 17 | No |
| Hospital 23 | 0 | 0 | 0 | 23 | 23 | No |
| Hospital 24 | 0 | 0 | 2 | 0 | 2 | No |
| Hospital 26 | 0 | 0 | 0 | 46 | 46 | No |

Counts refer to eligible cases after all clinical eligibility restrictions, before outcome-specific exclusions. Eligibility required documented preadmission indoor walking using no aid, a cane, a walker, or another walking aid, and permission for unrestricted full weight bearing immediately after surgery. Unknown mobility or weight-bearing permission was excluded. These mobility categories do not establish independence from human assistance.

The 11 hospitals marked Yes comprise the main cohort. The other 7 hospitals contribute 174 eligible cases only to the expanded-cohort analysis.

Table S5 Extreme-case bounds for early walking rates in the eligible cohort

| Year | Eligible N | Early walking n | Missing n | Lower bound % | Upper bound % |
| --- | --- | --- | --- | --- | --- |
| 2022 | 518 | 162 | 42 | 31.27 | 39.38 |
| 2023 | 781 | 272 | 75 | 34.83 | 44.43 |
| 2024 | 532 | 211 | 44 | 39.66 | 47.93 |
| 2025 | 697 | 336 | 55 | 48.21 | 56.1 |

Denominators are all eligible cases in the main 11-hospital cohort. Lower and upper bounds assign all unknown outcomes to non-early or early walking, respectively. These are unadjusted bounds, not confidence intervals.

Table S6 Characteristics by availability of the primary walking outcome

| Characteristic | Observed N=2312 | Missing N=216 |
| --- | --- | --- |
| Age, years | 86.0 [80.0, 91.0] | 91.0 [86.0, 94.0] |
| Age, years missing, n | 6 | 0 |
| BMI, kg/m2 | 20.1 [17.8, 22.5] | 20.2 [17.9, 22.2] |
| BMI, kg/m2 missing, n | 22 | 2 |
| Female sex | 1801/2311 (77.9) | 165/216 (76.4) |
| Cognitive impairment | 984/2300 (42.8) | 167/213 (78.4) |
| Unaided walking | 1379/2312 (59.6) | 55/216 (25.5) |
| Cane | 410/2312 (17.7) | 47/216 (21.8) |
| Walker | 446/2312 (19.3) | 95/216 (44.0) |
| Other aid | 77/2312 (3.3) | 19/216 (8.8) |
| Home | 1871/2311 (81.0) | 121/216 (56.0) |
| Residential facility | 395/2311 (17.1) | 87/216 (40.3) |
| Hospital inpatient | 45/2311 (1.9) | 8/216 (3.7) |
| Femoral neck fracture | 1287/2310 (55.7) | 79/216 (36.6) |
| Respiratory disease | 234/2304 (10.2) | 18/214 (8.4) |
| Cardiovascular disease | 562/2304 (24.4) | 58/214 (27.1) |
| Neurological disease | 322/2303 (14.0) | 33/214 (15.4) |
| 2022 | 476 (20.6) | 42 (19.4) |
| 2023 | 706 (30.5) | 75 (34.7) |
| 2024 | 488 (21.1) | 44 (20.4) |
| 2025 | 642 (27.8) | 55 (25.5) |

Continuous values are median [interquartile range]. Categorical denominators are cases with observed values for that characteristic; year percentages use the full column total.

Outcome availability refers to walking initiation on PODs 0–2. Missing outcomes include walking dates before surgery. BMI, body mass index; POD, postoperative day.

Table S7 Primary-outcome missingness by hospital and surgery year

| Hospital | 2022 | 2023 | 2024 | 2025 |
| --- | --- | --- | --- | --- |
| Hospital 02 | 0/5 (0.0) | 3/24 (12.5) | 0/4 (0.0) | 3/36 (8.3) |
| Hospital 03 | 5/53 (9.4) | 6/62 (9.7) | 6/47 (12.8) | 3/42 (7.1) |
| Hospital 04 | 9/123 (7.3) | 7/84 (8.3) | 15/102 (14.7) | 5/61 (8.2) |
| Hospital 08 | 11/69 (15.9) | 21/219 (9.6) | 4/114 (3.5) | 8/185 (4.3) |
| Hospital 09 | 2/45 (4.4) | 5/66 (7.6) | 4/49 (8.2) | 2/22 (9.1) |
| Hospital 11 | 2/82 (2.4) | 6/91 (6.6) | 3/81 (3.7) | 7/79 (8.9) |
| Hospital 12 | 1/11 (9.1) | 5/17 (29.4) | 5/41 (12.2) | 8/33 (24.2) |
| Hospital 13 | 2/46 (4.3) | 2/81 (2.5) | 0/19 (0.0) | 0/30 (0.0) |
| Hospital 16 | 3/11 (27.3) | 9/33 (27.3) | 3/17 (17.6) | 1/11 (9.1) |
| Hospital 17 | 1/19 (5.3) | 0/45 (0.0) | 0/4 (0.0) | 11/130 (8.5) |
| Hospital 19 | 6/54 (11.1) | 11/59 (18.6) | 4/54 (7.4) | 7/68 (10.3) |

Entries are missing / eligible (%) within the main 11-hospital cohort. Missing includes walking dates preceding surgery.

Table S8 Sensitivity analysis assigning blank walking-start dates to no early walking

| Year | Early / evaluable | Rate % | aOR (95% CI) | P value |
| --- | --- | --- | --- | --- |
| 2022 | 162/518 | 31.3 | 1.00 (reference) | — |
| 2023 | 272/777 | 35.0 | 1.28 (0.97–1.68) | 0.079 |
| 2024 | 211/528 | 40.0 | 1.80 (1.35–2.41) | <0.001 |
| 2025 | 336/693 | 48.5 | 2.78 (2.09–3.70) | <0.001 |

Within the main cohort, all 204 blank walking-start dates were assigned to no early walking; 12 negative intervals remained unknown. Descriptive denominator: 2,516.

The adjusted model used 2,476 complete covariate cases from 11 hospitals. No multiple imputation was performed for this sensitivity analysis. Adjustment matches Model 2.

This is an assumption-based scenario; absent dates were not clinically adjudicated as no walking initiation.

Table S9 Exploratory pairwise year comparisons in the main 11-hospital cohort

| Comparison | aOR (95% CI) | Unadjusted P | Holm-adjusted P |
| --- | --- | --- | --- |
| 2023 vs 2022 | 1.33 (1.01–1.75) | 0.040 | 0.043 |
| 2024 vs 2022 | 1.82 (1.36–2.44) | <0.001 | <0.001 |
| 2025 vs 2022 | 2.87 (2.16–3.83) | <0.001 | <0.001 |
| 2024 vs 2023 | 1.37 (1.05–1.78) | 0.021 | 0.043 |
| 2025 vs 2023 | 2.15 (1.68–2.77) | <0.001 | <0.001 |
| 2025 vs 2024 | 1.58 (1.20–2.07) | 0.001 | 0.003 |

Exploratory comparisons of early walking initiation using the same adjusted Model 2 and 2,312 cases as Table 3, pooled across 50 imputed datasets.

P values were Holm-adjusted across all six comparisons; 95% CIs are pointwise and not multiplicity-adjusted. The primary reference year remains 2022. OR, odds ratio; CI, confidence interval.

Table S10 Expanded 18-hospital cohort year associations for early walking

| Comparison | Model 1 OR (95% CI) | P | Model 2 aOR (95% CI) | P |
|---|---|---|---|---|
| 2022 (reference) | 1.00 (reference) | — | 1.00 (reference) | — |
| 2023 vs 2022 | 1.35 (1.05–1.75) | 0.020 | 1.34 (1.02–1.76) | 0.036 |
| 2024 vs 2022 | 1.75 (1.34–2.30) | <0.001 | 1.86 (1.39–2.48) | <0.001 |
| 2025 vs 2022 | 2.71 (2.09–3.53) | <0.001 | 2.92 (2.20–3.87) | <0.001 |
| Per one-year increase* | — | — | 1.43 (1.31–1.56) | <0.001 |

Supplementary expanded-cohort analysis: 2,482 cases from all 18 contributing hospitals (2,702 eligible cases). Reference year: 2022.

Model 1 includes surgery year and a hospital random intercept. Model 2 additionally includes age, sex, cognitive impairment, prefracture indoor mobility, prefracture residence, fracture type, histories of respiratory, cardiovascular, and neurological disease, and waiting time to surgery. Age and waiting time were modelled continuously. Waiting time is the registry-recorded number of days from injury to surgery.

Adjusted estimates were pooled across 50 multiply imputed datasets using Rubin’s rules. Outcomes were not imputed.

*From a separate adjusted model estimating a linear trend in log odds per one-year increase. OR, odds ratio; aOR, adjusted odds ratio; CI, confidence interval.

Table S11 Observed walking outcomes in the expanded 18-hospital cohort

| Year | Eligible N | Evaluable N | Events | Rate % (95% CI) | Missing n (%) |
|---|---|---|---|---|---|
| **Walking initiation on PODs 0–2** | | | | | |
| 2022 | 553 | 511 | 173 | 33.9 (29.9–38.1) | 42 (7.6) |
| 2023 | 781 | 706 | 272 | 38.5 (35.0–42.2) | 75 (9.6) |
| 2024 | 571 | 527 | 236 | 44.8 (40.6–49.0) | 44 (7.7) |
| 2025 | 797 | 738 | 394 | 53.4 (49.8–57.0) | 59 (7.4) |
| **Walking initiation on PODs 0–3** | | | | | |
| 2022 | 553 | 511 | 277 | 54.2 (49.9–58.5) | 42 (7.6) |
| 2023 | 781 | 706 | 381 | 54.0 (50.3–57.6) | 75 (9.6) |
| 2024 | 571 | 527 | 308 | 58.4 (54.2–62.6) | 44 (7.7) |
| 2025 | 797 | 738 | 517 | 70.1 (66.7–73.2) | 59 (7.4) |
| **FIM locomotion score ≥5 at postoperative week 1** | | | | | |
| 2022 | 553 | 508 | 88 | 17.3 (14.3–20.9) | 45 (8.1) |
| 2023 | 781 | 752 | 183 | 24.3 (21.4–27.5) | 29 (3.7) |
| 2024 | 571 | 554 | 115 | 20.8 (17.6–24.3) | 17 (3.0) |
| 2025 | 797 | 773 | 181 | 23.4 (20.6–26.5) | 24 (3.0) |

Rates use evaluable outcomes as the denominator; missing percentages use the eligible cohort in each year. Confidence intervals are Wilson 95% intervals.

Surgery day is POD 0. Blank walking-start dates (208) and dates preceding surgery (12) were treated as unknown, not as no early walking.

FIM locomotion score ≥5 includes supervision-level performance and should not be interpreted as complete independence. CI, confidence interval; FIM, Functional Independence Measure; POD, postoperative day.

FIM locomotion score was assessed at postoperative week 1, or at discharge if earlier. Deaths before assessment had missing FIM.
