## Supplementary Figures SI1-SI4 for "Temporal changes in early walking initiation after hip fracture surgery from 2022 to 2025 in a multicentre registry"

Archives of Osteoporosis


**Authors:** Keisuke Nakamura[1], Yasushi Kurobe[2], Keita Sue[3], Shinichi Sakurai[4], Shuhei Yamamoto[5], Yasuyuki Kurasawa[6], Tetsuroh Tamaru[7], Asami Fujiwara[8], and Kimito Momose[1]

**Affiliations:**

[1] Department of Physical Therapy, School of Health Sciences, Shinshu University, Matsumoto, Nagano, Japan

[2] Department of Rehabilitation, Fujimi-Kogen Hospital, Fujimi-Kogen Medical Center, Fujimi, Nagano, Japan

[3] Department of Rehabilitation, JA Nagano Kouseiren, Kakeyu-Misayama Rehabilitation Center Kakeyu Hospital, Ueda, Nagano, Japan

[4] Department of Rehabilitation, Saku Central Hospital, Saku, Nagano, Japan

[5] Department of Rehabilitation, Shinshu University Hospital, Matsumoto, Nagano, Japan

[6] Division of Physical Therapy, Department of Rehabilitation, Faculty of Health Sciences, Nagano University of Health and Medicine, Nagano, Japan

[7] Department of Rehabilitation, Nagano Chuo Hospital, Nagano, Nagano, Japan

[8] Department of Rehabilitation, Iida Municipal Hospital, Iida, Nagano, Japan

Corresponding author: Keisuke Nakamura

Corresponding author affiliation: Department of Physical Therapy, School of Health Sciences, Shinshu University, 3-1-1 Asahi, Matsumoto, Nagano 390-8621, Japan

Corresponding author email: keipons08@shinshu-u.ac.jp

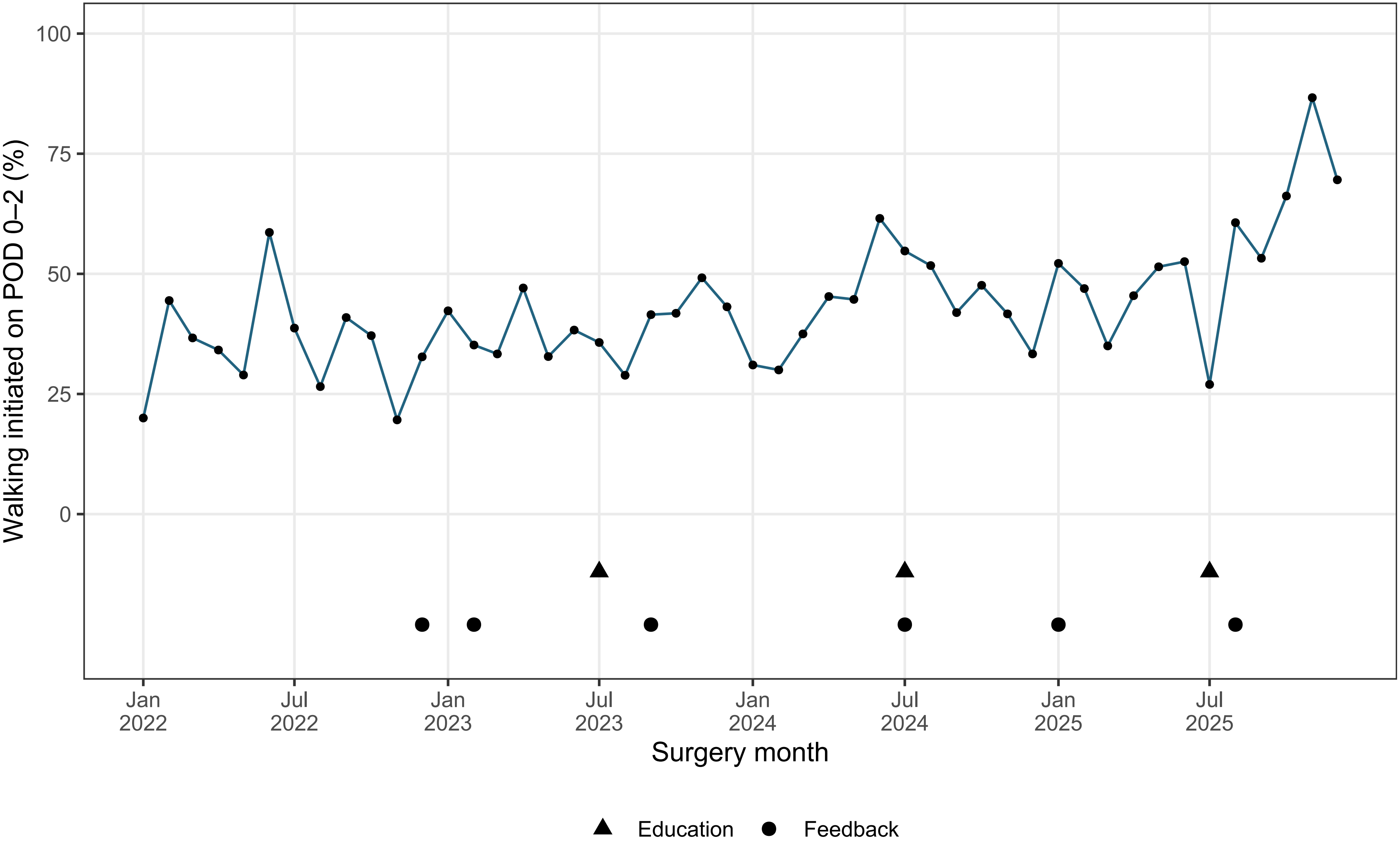


**Fig. SI1** Monthly observed rates of walking initiation on PODs 0–2. Main 11-hospital cohort. Monthly proportions use evaluable outcomes as denominators; connecting lines are descriptive. Triangles mark educational sessions; circles mark feedback reports emailed as PDF files. Markers show timing, not participation or intervention effects. Surgery day is postoperative day (POD) 0. Eligibility required preadmission indoor walking and permission for unrestricted full weight bearing immediately after surgery

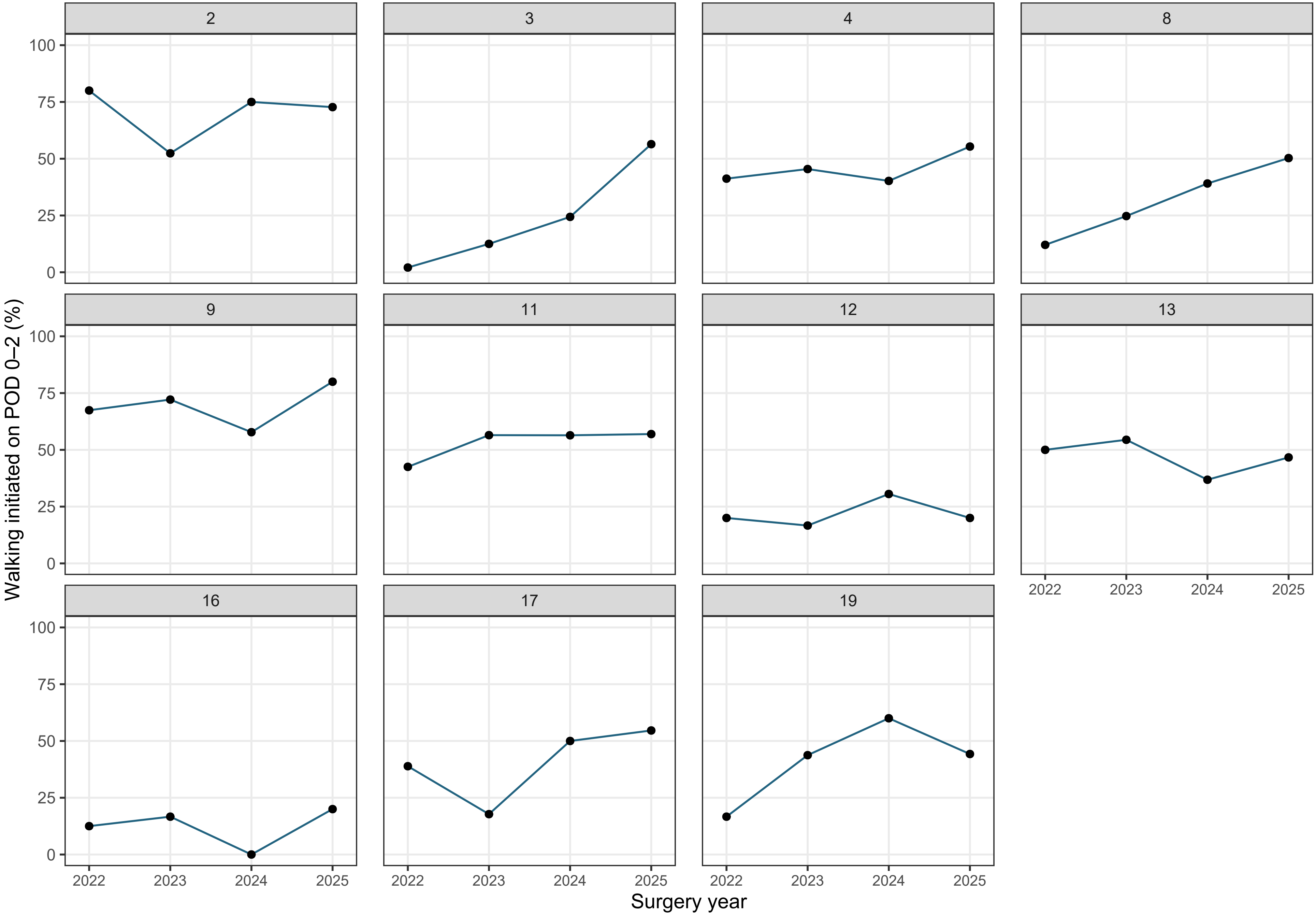



**Fig. SI2** Hospital-specific annual rates of walking initiation on PODs 0–2. Annual observed proportions for each of the 11 main-cohort hospitals. Denominators are cases with evaluable outcomes. Lines connect observed proportions and are not fitted slopes. Hospital sample sizes vary by year (Table S4). POD, postoperative day. Eligibility required preadmission indoor walking and permission for unrestricted full weight bearing immediately after surgery

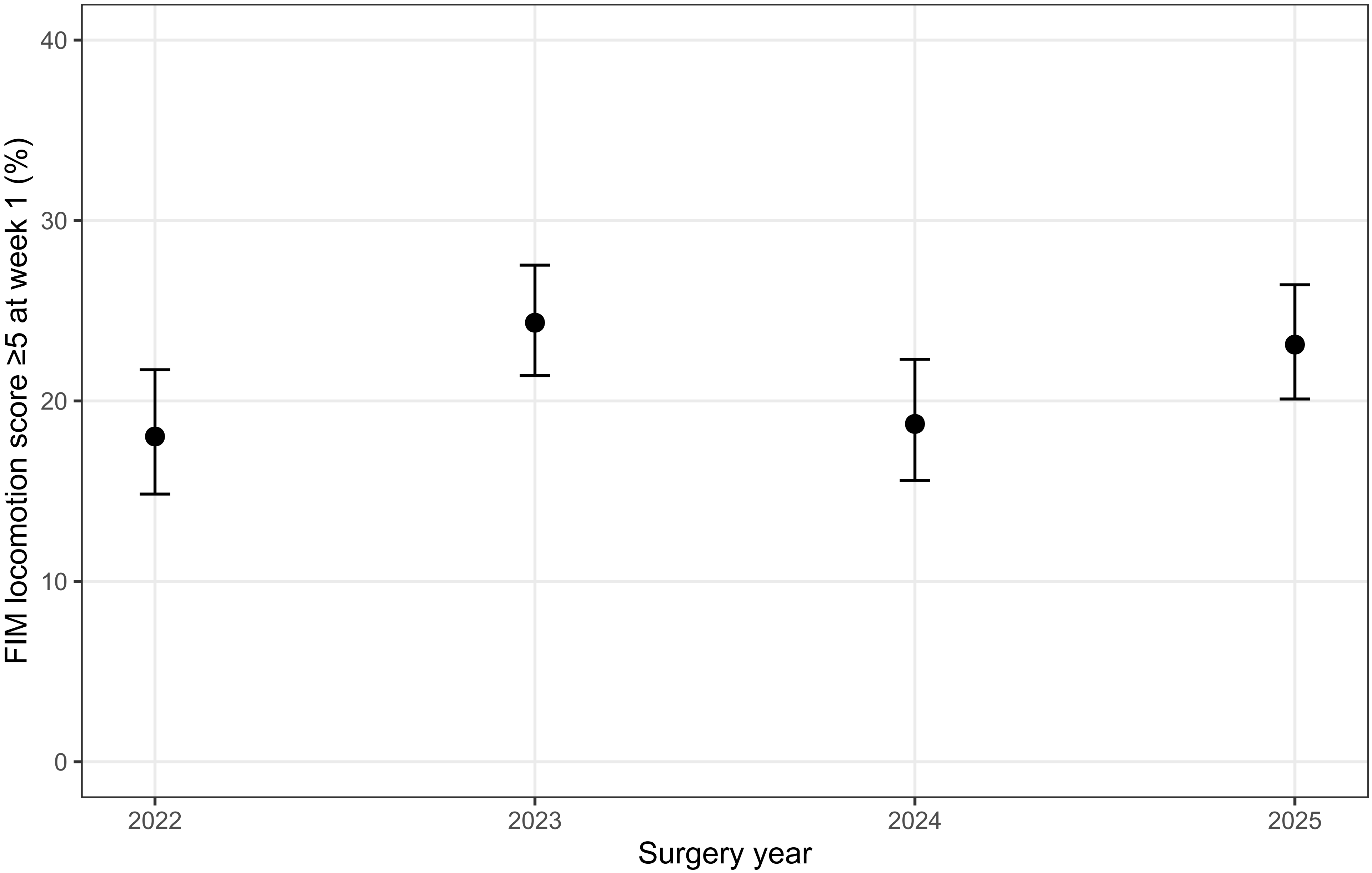


**Fig. SI3** Observed rates of FIM locomotion score ≥5 at postoperative week 1. Observed proportions among 477, 752, 518, 679 evaluable cases in 2022–2025, respectively; error bars are Wilson 95% confidence intervals. FIM locomotion score ≥5 includes supervision and is not equivalent to complete independence. Discharge assessments were used if earlier than week 1; deaths before assessment had missing FIM. Outcomes were not imputed. Adjusted estimates appear in Table S2. FIM, Functional Independence Measure. Eligibility required preadmission indoor walking and permission for unrestricted full weight bearing immediately after surgery

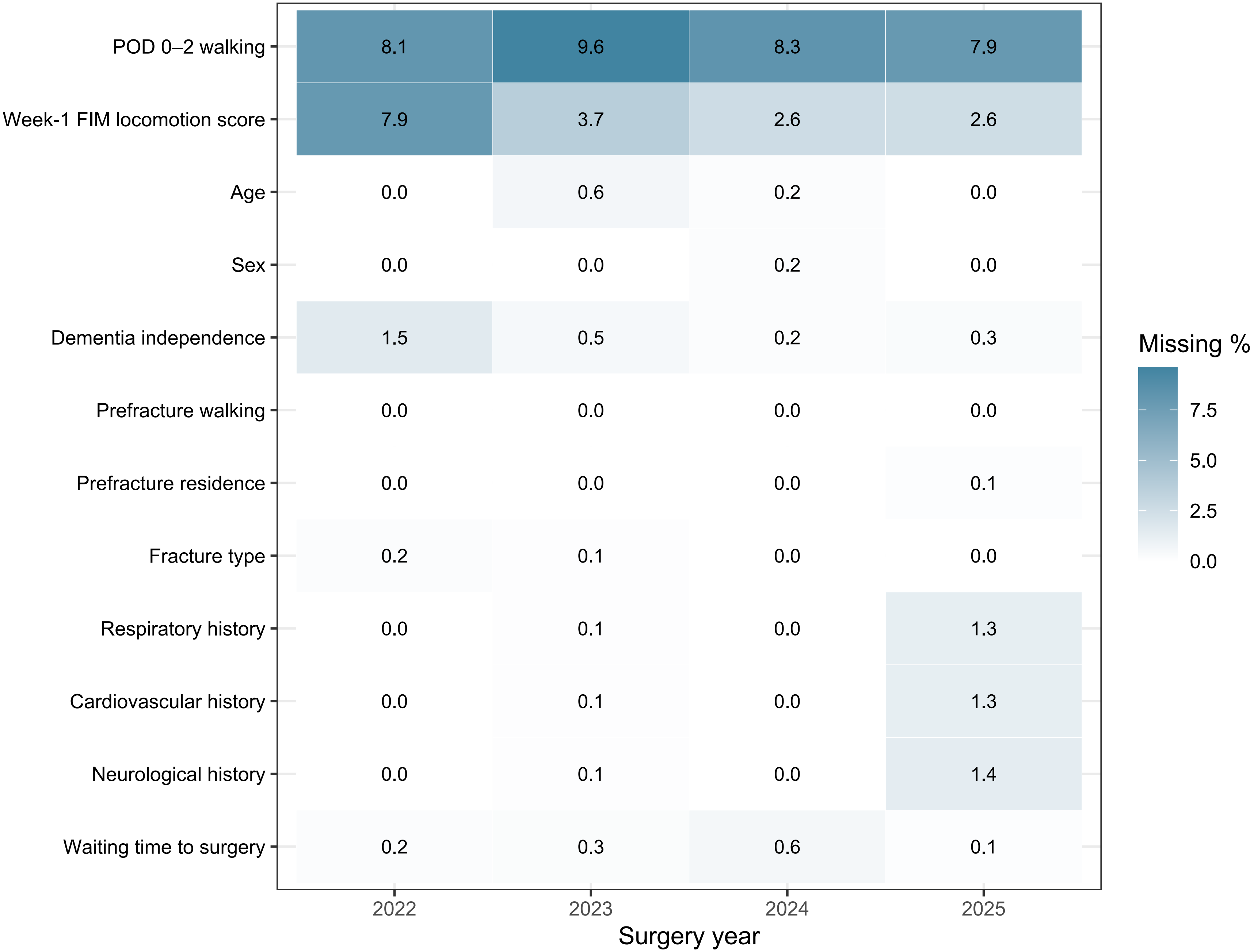



**Fig. SI4** Missing or indeterminate values by surgery year before imputation. Missing or indeterminate values as percentages of 518, 781, 532, 697 eligible cases in 2022–2025, respectively, in the main 11-hospital cohort. Unknown walking outcomes include dates preceding surgery. The figure shows outcomes and adjustment variables, including waiting time to surgery; Table S3 also includes descriptive variables. Preadmission mobility was required to be observed for eligibility. Eligibility required preadmission indoor walking and permission for unrestricted full weight bearing immediately after surgery. Waiting time is the registry-recorded number of days from injury to surgery
